# Prediagnostic Circulating Tumor HPV DNA and HPV16 E6 Antibodies in Oropharyngeal and Anal Cancer

**DOI:** 10.64898/2026.12.16.26370631

**Authors:** Krystle A. Lang Kuhs, Hilary A. Robbins, Xiaoshuang Feng, Li Chen, Tim Waterboer, Yana Al-Inaya, Dipon Das, Samuli Eldfors, Daniel L. Faden

## Abstract

HPV16 E6 antibodies identify individuals at increased risk of HPV-associated cancer years before diagnosis but provide limited information about when cancer may become clinically detectable. We evaluated prediagnostic circulating tumor HPV DNA (ctHPVDNA) and HPV16 E6 antibodies in a nested case-control study of 73 oropharyngeal cancer cases, 19 anal cancer cases, and 183 matched controls. ctHPVDNA was detected in 28.8% of oropharyngeal and 63.2% of anal cancer cases, compared with 1.4% and 0% of matched controls, respectively. ctHPVDNA detection increased significantly as diagnosis approached, while HPV16 E6 seropositivity remained relatively stable. Serial specimens demonstrated ctHPVDNA detection up to 13.3 years before oropharyngeal and 16.3 years before anal cancer diagnosis, with quantitative levels generally increasing over time. HPV16 E6 antibodies identified more future oropharyngeal cancers, whereas ctHPVDNA identified more future anal cancers. These findings support further investigation of complementary biomarker strategies for early detection of HPV-associated cancers.

## INTRODUCTION

Human papillomavirus (HPV) causes approximately 5% of cancer cases worldwide^1,2^ and is responsible for approximately 70% of oropharyngeal and 90% of anal cancers.^3,4^ Despite prophylactic HPV vaccination, the incidence of these cancers continues to rise,^5–10^ highlighting the need for effective early detection strategies.

Antibodies against the HPV16 E6 oncoprotein are promising blood-based biomarkers for early detection of HPV-associated cancers. HPV16 E6 antibodies are present in approximately 90% of individuals with HPV-associated oropharyngeal cancer and can be detected up to 25 years before diagnosis. For anal cancer, sensitivity may reach 64% within 5 years of diagnosis among immunocompetent people. However, the prolonged interval between HPV16 E6 antibody detection and cancer diagnosis limits clinical utility, as seropositivity offers little guidance on when diagnostic evaluation is warranted. A recent prospective study found that HPV16 E6 seropositive individuals may require repeated clinical evaluations before cancer is detected. Additional biomarkers may help identify when these individuals should undergo further evaluation.

Circulating tumor DNA (ctDNA) is emerging as a blood-based approach to early cancer detection. Although current multicancer detection assays demonstrate limited sensitivity for early-stage disease,^17^ HPV-associated cancers present a unique opportunity because assays can target viral DNA rather than rare tumor-specific mutations or methylation signals. We and others have shown that ctHPVDNA is detectable in nearly all patients with HPV-associated oropharyngeal and anal cancers at diagnosis using ultrasensitive HPV whole-genome sequencing (WGS) approaches, with high specificity in cancer-free controls (sensitivity 99%, specificity 99%).^18–23^ ctHPVDNA also changes dynamically with tumor burden and is used clinically for post-treatment surveillance.^18–22^

However, the prediagnostic behavior of ctHPVDNA, and its relationship to HPV16 E6 antibodies, remains poorly understood. Previous studies have been limited by small sample sizes and single-institution designs.^24,25^ Using serial prediagnostic plasma specimens from the Prostate, Lung, Colorectal, and Ovarian (PLCO) Cancer Screening Trial, we characterized longitudinal changes in ctHPVDNA detection and quantitative levels before oropharyngeal and anal cancer diagnosis and evaluated whether ctHPVDNA provides complementary information to HPV16 E6 antibodies about proximity to diagnosis.

## RESULTS

### Participant characteristics

The analysis included 73 oropharyngeal cancer cases with 145 matched controls and 19 anal cancer cases with 38 matched controls (**Table 1**). Median age at diagnosis was 73 years for both cancer sites. Median lead time from blood collection to diagnosis was 6.4 years (range, 0.6–16.6) for oropharyngeal and 4.8 years (range, 0.06–14.1) for anal cancer.

**Table 1.** Participants with oropharyngeal and anal cancer, and matched control participants, selected from the Prostate, Lung, Colorectal, and Ovarian Cancer Screening Trial for analysis of ctHPVDNA.

|  | **Oropharynx** |  | **Anal** |  |
|  | **Cases** | **Controls** | **Cases** | **Controls** |
|---|---|---|---|---|
| **Participants**, N | 73 | 145 | 19 | 38 |
| **Sex**, N (%) |  |  |  |  |
| Male | 62 (84.9%) | 123 (84.8%) | 6 (31.6%) | 12 (31.6%) |
| Female | 11 (15.1%) | 22 (15.2%) | 13 (68.4%) | 26 (68.4%) |
| **Age at blood draw**, median (range), years | 65 (58 - 77) | 65 (58 - 78) | 64 (61 - 75) | 64 (60 - 76) |
| **Age at cancer diagnosis**, median (range), years | 73 (62 - 88) | -- | 73 (61 - 82) | -- |
| **Lead time from blood draw to diagnosis**, median (range)<sup>1</sup>, years |  |  |  |  |
| ctHPVDNA measurements | 6.4 (0.6 - 16.6) | -- | 4.8 (0.06-14.1) | -- |
| HPV16 E6 measurements | 6.5 (0.6 - 16.6) | -- | 4.8 (0.06-14.1) | -- |
| **Race/ethnicity**, N (%) |  |  |  |  |
| Non-Hispanic White | 68 (93.2%) | 135 (93.1%) | 19 (100.0%) | 38 (100%) |
| Non-Hispanic Black | 2 (2.7%) | 4 (2.8%) | 0 (0.0%) | 0 (0.0%) |
| Other | 3 (4.1%) | 6 (4.2%) | 0 (0.0%) | 0 (0.0%) |
| **Smoking** |  |  |  |  |
| Current | 15 (20.6%) | 27 (18.6%) | 5 (26.3%) | 11 (29.0%) |
| Former | 40 (54.8%) | 79 (54.5%) | 8 (42.1%) | 13 (34.2%) |
| Never | 18 (24.7%) | 39 (26.9%) | 6 (31.6%) | 14 (36.8%) |
| **SEER Summary Stage** |  |  |  |  |
| Localized | 5 (6.9 %) | -- | 6 (31.6%) | -- |
| Regional | 32 (43.8%) | -- | 3 (15.8%) | -- |
| Distant | 3 (4.1%) | -- | 0 (0.0%) | -- |
| Unknown or missing | 33 (45.2%) |  | 10 (52.6%) |  |
| **HPV16 E6 positivity** |  |  |  |  |
| Negative | 41 (56.1%) | 145 (100%) | 12 (63.2%) | 38 (100%) |
| Positive | 31 (42.5%) | 0 (0.0%) | 7 (36.8%) | 0 (0.0%) |
| Missing | 1 (1.4%) | 0 (0.0%) | 0 (0.0%) | 0 (0.0%) |

<sup>1</sup>ctHPVDNA and HPV16 E6 measurements were not obtained from the same specimen for all participants.

### ctHPVDNA detection increases with proximity to cancer diagnosis

ctHPVDNA was detected in prediagnostic plasma from 21 of 73 oropharyngeal cancer cases (28.8%) compared with 2 of 145 matched controls (1.4%; OR: 20.5, 95% CI: 4.8 to 87.6, P<0.0001) (**Table 2; Supplemental Table 1**). Among anal cancer cases, ctHPVDNA was detected in 12 of 19 cases (63.2%) compared with none of the matched 38 controls (OR: 33.6, 95% CI: 7.1 to infinity, P<0.0001).

**Table 2:** Sensitivity and specificity of ctHPVDNA and HPV16 E6 antibodies for oropharyngeal and anal cancers selected from the Prostate, Lung, Colorectal, and Ovarian Cancer Screening Trial, overall and by lead time prior to diagnosis.

|  | **Oropharyngeal Cancer** |  |  |  | **Anal Cancer** |  |  |  |
| **Sensitivity** |  | ctHPVDNA | HPV16 E6 Antibodies |  |  | ctHPVDNA | HPV16 E6 Antibodies |  |
|  | **Case (N)** | **Point Estimate (95% CI)** | **Point Estimate (95% CI)** | ***P*-value** | **Case (N)** | **Point Estimate (95% CI)** | **Point Estimate (95% CI)** | ***P*-value** |
|---|---|---|---|---|---|---|---|---|
| **All Cases** | 73 | 28.8% (18.8% to 40.6%) | 43.1% (31.4% to 55.3%) | 0.013 | 19 | 63.2% (38.4% to 83.7%) | 36.8% (16.3% to 61.6%) | 0.180 |
| Lead time to diagnosis<sup>1</sup> |  |  |  |  |  |  |  |  |
| ≤2 years | 17 | 47.1% (23.0% to 72.2%) | 41.2% (18.4% to 67.1%) | 1 | 7 | 85.7% (42.1% to 99.6%) | 28.6% (3.7% to 71%) | 0.125 |
| >2 to ≤5 years | 10 | 50.0% (18.7% to 81.3%) | 60.0% (26.2% to 87.8%) | 1 | 3 | 100% (29.2% to 100%) | 100% (29.2% to 100%) | 1 |
| >5 to ≤10 years | 31 | 22.6% (9.6% to 41.1%) | 38.7% (21.8% to 57.8%) | 0.125 | 5 | 20% (0.5% to 71.6%) | 20% (0.5% to 71.6%) | 1 |
| >10 years | 15 | 6.7% (0.2% to 31.9%) | 42.9% (17.7% to 71.1%) | 0.062 | 4 | 50% (6.8% to 93.2%) | 25% (0.6% to 80.6%) | 1 |
| **Specificity** |  | ctHPVDNA | HPV16 E6 Antibodies |  |  | ctHPVDNA | HPV16 E6 Antibodies |  |
|  | **Control (N)** | **Point Estimate (95% CI)** | **Point Estimate (95% CI)** | ***P*-value** | **Control (N)** | **Point Estimate (95% CI)** | **Point Estimate (95% CI)** | ***P*-value** |
| **All Controls** | 145 | 98.6% (95.1% to 99.8%) | 100% (97.5% to 100%) | 0.500 | 38 | 100% (90.7% to 100%) | 100% (90.7% to 100%) | 1 |

<sup>1</sup>Subgroups were determined by the lead time of ctHPVDNA. Excluding subjects with mismatched ctHPVDNA and HPV16 E6 lead times did not change our conclusions (see Supplemental Table 2).

For both cancer sites, ctHPVDNA sensitivity increased significantly as diagnosis approached (P=0.010 for oropharyngeal and P=0.047 for anal cancer, **Supplemental Figure 2A**). Among oropharyngeal cancer cases, ctHPVDNA detection increased from 6.7% in specimens collected more than 10 years before diagnosis to 47.1% within 2 years of diagnosis (**Table 2**). Among anal cancer cases, detection increased from 50.0% to 85.7% over the same interval.

In contrast, HPV16 E6 seropositivity remained relatively stable across prediagnostic time intervals (P=0.167 for oropharyngeal and P=0.537 for anal cancer, **Supplemental Figure 2B**). Overall, HPV16 E6 seropositivity was more frequent than ctHPVDNA among future oropharyngeal cancer cases (43.1% vs. 28.8%, P=0.013, **Table 2**), largely reflecting greater detection at longer lead times (more than 5 years before diagnosis). Among anal cancer cases, ctHPVDNA detection was more frequent than HPV16 E6 seropositivity (63.2% vs. 36.8%), although this difference was not statistically significant (P=0.180, **Table 2**).

### ctHPVDNA detection increases with proximity to diagnosis among HPV16 E6 seropositive cases

Among HPV16 E6 seropositive cases, which are highly likely to represent HPV-driven cancers,^12–14,26–28^ ctHPVDNA was detected in 61.3% of oropharyngeal cancer cases and 71.4% of anal cancer cases (**Supplemental Table 3**).

ctHPVDNA detection increased significantly as diagnosis approached both for oropharyngeal (P=0.007) and anal cancer (P=0.028; **Figure 1**). Within 2 years of oropharyngeal cancer diagnosis, ctHPVDNA was detected in all 7 HPV16 E6 seropositive cases (100%). Similarly, ctHPVDNA was detected in all 5 HPV16 E6 seropositive anal cancer cases (100%) within 5 years of diagnosis (**Supplemental Table 3**).

**Figure 1.**
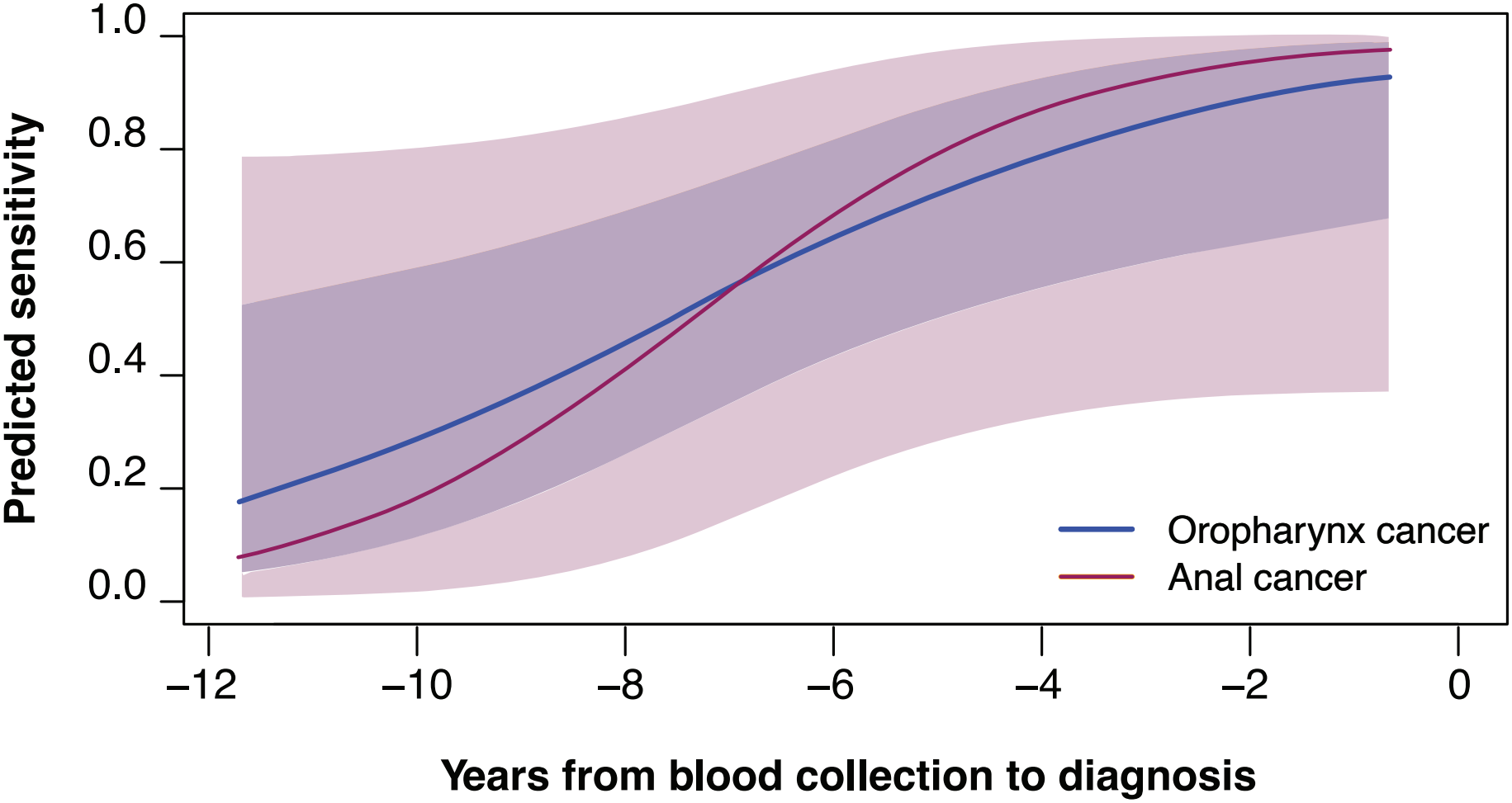
Modeled sensitivity of ctHPVDNA over time in HPV16 E6 seropositive oropharynx and anal cancer cases (n=31 and n=7, respectively). Predicted sensitivity from logistic or penalized logistic regression models is shown on the y-axis, with years from blood collection to diagnosis on the x-axis. Oropharynx cancer is presented in blue and anal cancer in red. Shaded bands indicate pointwise 95% confidence intervals.

### HPV16 E6 antibodies and ctHPVDNA identify overlapping but distinct cancer cases

Biomarker overlap was incomplete for both cancer sites (Figure 2). Among oropharyngeal cancers positive for at least one biomarker (n=33), 19 (57.6%) were positive for both HPV16 E6 antibodies and ctHPVDNA, 12 (36.4%) were positive for HPV16 E6 alone, and 2 (6.1%) were positive for ctHPVDNA alone. Among anal cancers positive for at least one biomarker (n=14), 5 (35.7%) were positive for both biomarkers, 2 (14.3%) were positive for HPV16 E6 antibodies alone, and 7 (50.0%) were positive for ctHPVDNA alone.

**Figure 2.**
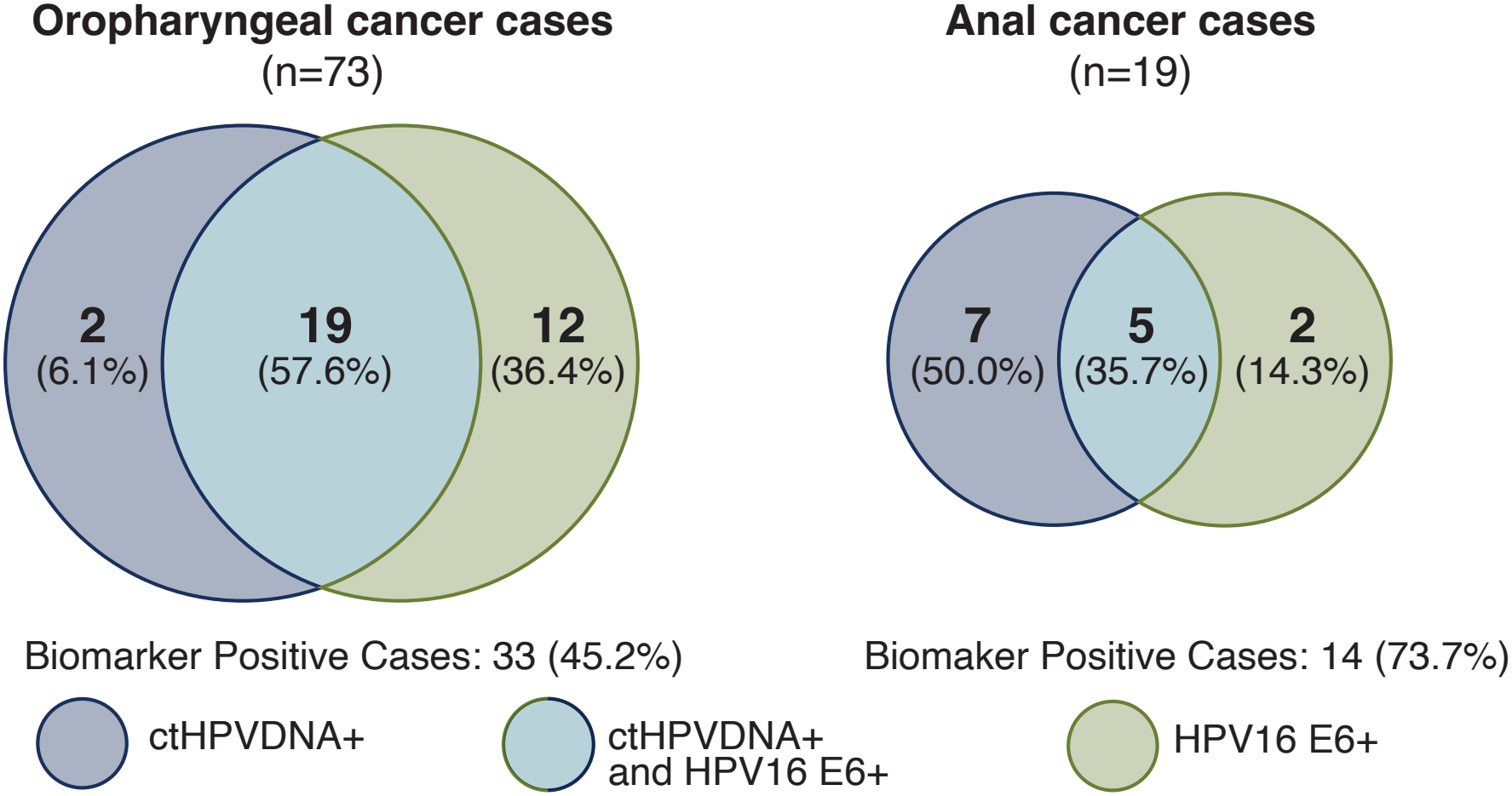
Overlap between ctHPVDNA positivity and HPV16 E6 seropositivity in oropharyngeal and anal cancer cases. Venn diagrams compare ctHPVDNA positivity and HPV16 E6 seropositivity among participants later diagnosed with oropharyngeal cancer (n = 73) or anal cancer (n = 19), respectively. Numbers indicate the count of patients positive for ctHPVDNA only, E6 serology only, or both biomarkers.

### Serial ctHPVDNA measurements reveal dynamic changes before cancer diagnosis

The longest observed lead times for ctHPVDNA detection were 13.3 years for oropharyngeal cancer and 16.3 years for anal cancer (**Figure 3A**). Serial prediagnostic specimens were available for 27 ctHPVDNA-positive cases (18 oropharyngeal and 9 anal cancers). Among the 18 ctHPVDNA-positive oropharyngeal cancers, 10 (56%) had detectable ctHPVDNA in all available serial specimens, with a median interval of 3.5 years (range: 1.9 to 13.3 years) between the first positive specimen and diagnosis. The remaining 8 cases (44.4%) converted from ctHPVDNA-negative to ctHPVDNA-positive during follow-up, with a median interval of 4.7 years (range: 0.6 to 8.9 years) between conversion and diagnosis. Among the 9 ctHPVDNA-positive anal cancer cases, 3 (33.3%) had detectable ctHPVDNA in all available serial specimens, with a median interval of 3.7 years (range: 1.0 to 12.1 years) between the first positive specimen and diagnosis. The remaining 6 cases (66.7%) converted from ctHPVDNA-negative to ctHPVDNA-positive during follow-up, with a median of 2.4 years (range: 1.2 to 15.4 years) between conversion and diagnosis (**Figure 3A**).

**Figure 3.**
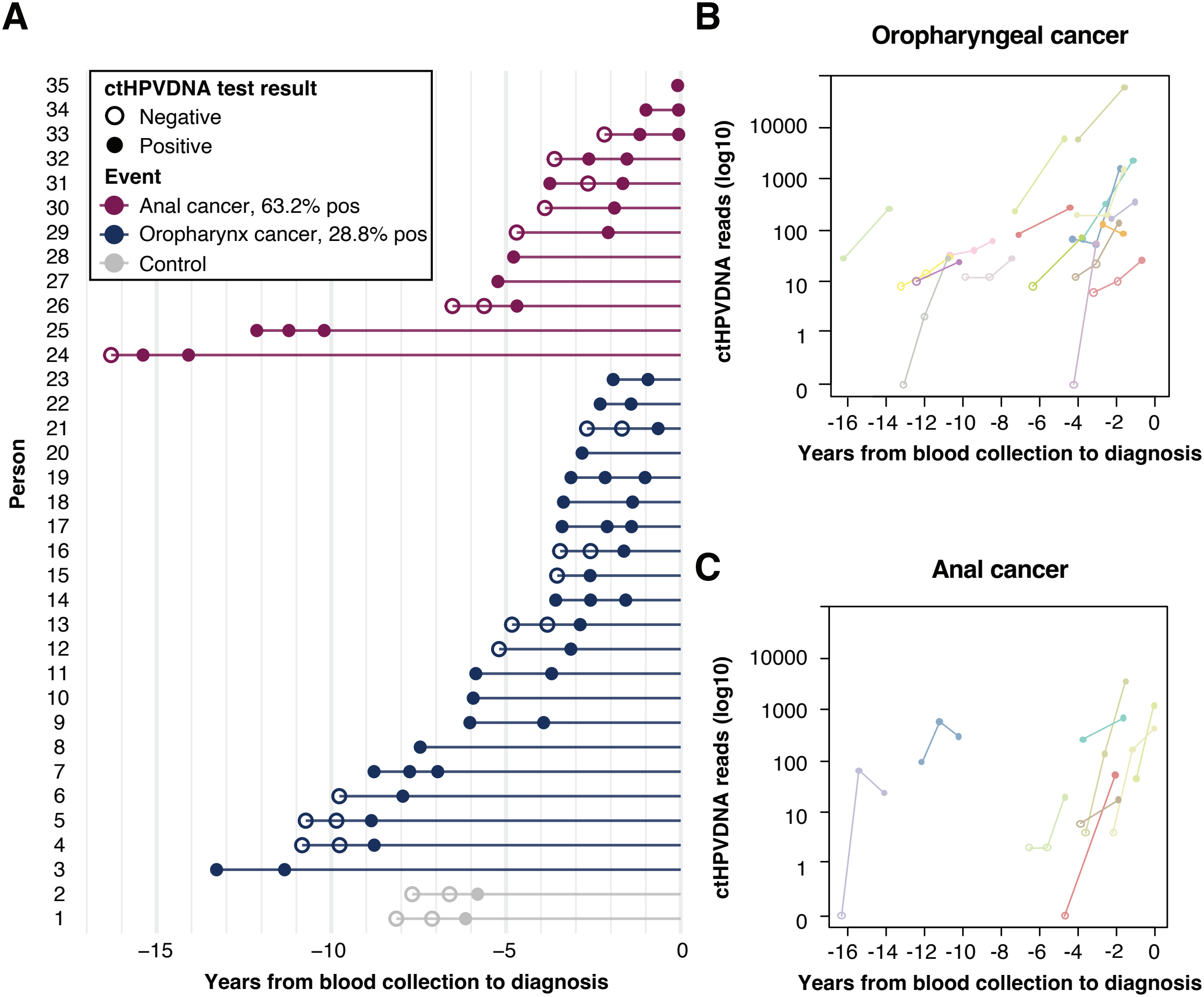
Prediagnostic ctHPVDNA testing results among anal and oropharyngeal cancer cases, and the two controls with a positive result, selected from the Prostate, Lung, Colorectal, and Ovarian Cancer Screening Trial. Footnote: (A) Serial testing results for ctHPVDNA-positive cases and controls with serial specimens organized by years from blood collection to diagnosis. Each specimen is represented by a circle and connected to the next specimen from the same participant by a solid line of the same color. Open circles represent specimens that were negative for ctHPVDNA and filled circles represent specimens that tested positive. Panels B and C show serial ctHPVDNA reads for (B) oropharyngeal and (C) anal cancer cases. The y-axis shows ctHPVDNA read count (log10), and the x-axis shows years from blood collection to diagnosis.

Two of 145 oropharyngeal cancer controls tested positive for ctHPVDNA. One remained positive on repeat testing of an independent plasma aliquot and was subsequently diagnosed with an upper gastrointestinal cancer. All earlier specimens from both controls tested negative (**Figure 3A**).

Quantitative ctHPVDNA read counts generally increased over time as diagnosis approached (**Figure 3B-C**). However, two anal cancer cases with the longest lead times (16.3 and 12.1 years) demonstrated an initial increase followed by a subsequent decline in ctHPVDNA levels.

### HPV integration and rearrangement events are detectable before cancer diagnosis

HPV integration and rearrangement events were evaluated using the previously validated HPV-SIGNAL classifier.^23^ These events were detected in 8 prediagnostic specimens, with the earliest detection occurring 6 years before diagnosis (**Supplemental Figure 3**). Among 3 participants with serial specimens demonstrating HPV rearrangement events, the same rearrangements were detected longitudinally within each individual, with their relative abundance increasing as diagnosis approached.

## DISCUSSION

In this nested case-control study, ctHPVDNA detection increased as cancer diagnosis approached, whereas HPV16 E6 seropositivity remained relatively stable. These differences suggest that the two biomarkers capture complementary information during the prediagnostic period. Biomarker performance also differed between oropharyngeal and anal cancers, with potential implications for early detection strategies.

Previous studies of prediagnostic ctHPVDNA detection have been limited by small sample sizes and single-institution designs.^24,25^ Rettig et al. detected ctHPVDNA in three of ten HPV16-positive oropharyngeal cancers up to 43 months before diagnosis using a first-generation droplet digital assay.^24^ More recent studies using HPV-DeepSeek extended detection to 10 years before oropharyngeal cancer diagnosis^25^ and 7.2 years before anal cancer.^29^ In the present study, ctHPVDNA was detected up to 13.3 years before oropharyngeal cancer and 16.3 years before anal cancer diagnosis. Our longitudinal analyses demonstrate that ctHPVDNA detection and quantitative levels increase as diagnosis approaches, providing temporal information that complements the relatively stable HPV16 antibody response.

Specificity is particularly important for screening targeting relatively uncommon malignancies, such as HPV-associated oropharyngeal and anal cancers. ctHPVDNA was undetectable in 181 of 183 controls (98.9%). Of the two controls with detectable ctHPVDNA, one tested negative on repeat analysis, suggesting a potential technical artifact. The other remained positive on testing of an independent plasma aliquot and was subsequently diagnosed with an upper gastrointestinal cancer. Although the HPV status of this malignancy was unknown, the ctHPVDNA signal may have originated from an undiagnosed HPV-associated malignancy. Larger studies are needed to establish assay specificity to further evaluate the clinical significance of ctHPVDNA detection in individuals without a known HPV-associated cancer.

Serial prediagnostic specimens provided additional insights into ctHPVDNA dynamics. Among cases with detectable ctHPVDNA, quantitative levels generally increased as diagnosis approached, potentially reflecting increasing tumor burden and DNA shedding. Two anal cancer cases, however, demonstrated an initial increase followed by declining ctHPVDNA levels approximately 10–15 years before diagnosis. One possible explanation is transient regression of precursor lesions before eventual progression, a phenomenon well described in anal carcinogenesis.^30,31^ Alternatively, prolonged ctHPVDNA detection may reflect very early invasive disease. Consistent with this possibility, HPV integration—a genomic alteration associated with malignant progression—was detected closer to diagnosis and increased over time within individuals. However, integration events require higher levels of tumor-derived cfDNA for detection and may therefore be undetectable at the earliest stages of disease.

A recent prospective study highlighted a limitation of HPV16 E6 antibody screening: individuals identified as high risk may require repeated clinical evaluations before cancer becomes detectable.^16^ Serial ctHPVDNA measurements may help address this challenge by providing dynamic information about the proximity to diagnosis. Although ctHPVDNA was detectable more than a decade before diagnosis, its quantitative levels generally increased over time. Serial measurement may therefore provide more information about proximity to diagnosis than a single test. HPV16 E6 antibodies identified more future oropharyngeal cancers, particularly at longer lead times, whereas ctHPVDNA identified more future anal cancers. The incomplete overlap between the biomarkers indicates that strategies relying on either biomarker alone, or requiring dual positivity, may miss some cancers. These findings support prospective evaluation of HPV16 E6-based risk stratification followed by serial ctHPVDNA monitoring for oropharyngeal cancer, while recognizing that different approaches may be needed for anal cancer.

This study represents the largest evaluation of prediagnostic ctHPVDNA to date, with strengths including prediagnostic specimens collected within a well-characterized prospective cohort, blinded biomarker analysis, serial specimens spanning more than 15 years before diagnosis, and direct comparison with HPV16 E6 antibodies. This study has several limitations. First, the number of cancer cases was modest, particularly for anal cancer and time-stratified analyses, limiting the precision of detection estimates. Second, tumor HPV status was unavailable, preventing restriction to HPV-driven cancers and potentially underestimating biomarker sensitivity. Third, archived plasma specimens were collected decades ago, were available in limited volumes (400 μL), and were not collected under conditions optimized for ctHPVDNA analysis, potentially affecting detection. Fourth, serial testing was conducted among cases with detectable ctHPVDNA closest to diagnosis; thus, the observed trajectories may not be fully representative of all cases. Finally, HPV16 E6 antibodies and ctHPVDNA were not measured contemporaneously in all cases, and the study population consisted predominantly of older White adults, potentially limiting generalizability. Prospective studies are needed to determine whether serial ctHPVDNA measurements can improve the timing of diagnostic evaluation among individuals at increased risk of HPV-associated cancer.

In conclusion, ctHPVDNA detection and quantitative levels changed during the years preceding oropharyngeal and anal cancer diagnosis, whereas HPV16 E6 seropositivity remained relatively stable. These distinct temporal patterns support evaluating the two biomarkers together in prospective early detection studies.

## METHODS

### Study cohort

The Prostate, Lung, Colorectal, and Ovarian (PLCO) Cancer Screening Trial enrolled 154,936 adults aged 55 to 74 years across 10 U.S. centers between 1993 and 2001 to evaluate the effect of cancer screening on disease-specific mortality.^32^ Participants were randomized 1:1 to usual care or screening for the four PLCO cancers. Incident cancers were ascertained through multiple sources, including self-report, death certificates, National Death Index linkage, and next-of-kin reports. All participants provided written informed consent, and the study was approved by institutional review boards at participating centers and the National Cancer Institute.

### Selection of cases and controls

This study builds on two prior investigations of HPV16 E6 seropositivity nested within the screening arm of the PLCO trial.^12,13^ Combined, these studies evaluated HPV16 E6 antibodies in all available prediagnostic specimens from 86 oropharyngeal^13^ and 21 anal cancer cases. Controls were selected from participants who were alive and free of the corresponding cancer at the time of diagnosis of the index case and matched on date of birth, sex, race/ethnicity, smoking status, date of first blood collection, and study year of the target blood sample.

For the current study, controls were selected at a 2:1 ratio to cases, prioritizing those with prior HPV serologic testing. Because specimens were unavailable for some previously identified cases, and additional eligible cases were identified during the study period, the study population initially included 74 oropharyngeal cancer cases with 148 matched controls, and 19 anal cancer cases with 38 matched controls.

ctHPVDNA testing was performed for all participants, while HPV16 E6 antibody testing was conducted on specimens that had not been previously tested, as described below. To maximize testing efficiency, we analyzed the specimen collected closest to the diagnosis for each case and the corresponding specimen from matched controls, as these were considered most likely to contain detectable ctHPVDNA. For cases with detectable ctHPVDNA in the initial specimen, all available earlier serial specimens were subsequently tested. For controls with detectable ctHPVDNA, an independent aliquot from the same collection time point was tested to confirm the result, along with any available earlier serial specimens.

### HPV16 E6 serologic testing

Seroreactivity against the HPV16 E6 protein was determined in 50 μL of serum using multiplex serology, an antibody detection method based on a glutathione S-transferase capture assay in combination with fluorescent bead technology.^33–36^ This assay is highly reproducible; an analysis of serum specimens from 114 oropharyngeal cancer patients found an intra-individual correlation of 1.0 for HPV16 E6 seropositivity.^11^ Antibody levels were quantified as median fluorescence intensity (MFI), and HPV16 E6 seropositivity was defined as MFI ≥1000.^11,37,38^ Although the two rounds of HPV16 E6 testing were conducted several years apart, the assay’s high reproducibility and temporal stability support combining these measurements in the present analysis.

### ctHPVDNA testing

Cell-free DNA (cfDNA) extraction, sequencing, and analysis by HPV-DeepSeek were performed as described previously, with the exception that cfDNA was extracted from 400 μL of frozen plasma, and 3–50 ng of total cfDNA was used for library preparation.^23,25,29,39–42^ The main steps are: (1) end repair and A-tailing; (2) KAPA Universal UMI adapter ligation; (3) PCR amplification with KAPA UDI primer mixes; (4) preparation of four-plex library pools for hybrid capture; (5) hybrid-capture enrichment with customized KAPA HyperCap Target Enrichment Probes designed against the whole genomes of 42 HPV genotypes and selected human regions; (6) PCR amplification of the enriched libraries; (7) pooling and normalization of libraries for sequencing. Paired-end sequencing was conducted on an Illumina NovaSeq X with roughly 15 million reads per sample. A custom bioinformatics pipeline was used to process and analyze the sequencing data as previously described.^23,25,29,39–42^ Briefly, sequencing reads first underwent adapter trimming and quality filtering with fastp (version 0.22.0), followed by UMI deduplication with fgbio (version 2.1.0), and were aligned to a custom reference genome encompassing hg38 and 64 HPV reference genomes using bwa-mem (version 0.7.17). HPV genotype was determined by the HPV reference genome to which the sequencing reads aligned. The number of unique UMI-deduplicated HPV reads was used as the ctHPVDNA read count output, and the fraction of HPV genome detected was used as the HPV genome coverage output. The assay threshold was established previously through analytical dilutional experiments, with 10 ctHPVDNA read counts and 10% HPV genome coverage defined as the cut point for a positive test. Technical failures were prespecified as specimens in which library preparation failed and no material remained for repeat testing. A SNP fingerprinting panel was used to ensure serial specimens matched within a participant. Specimens with discordant SNP fingerprints, or where the sex did not match the sex provided in the PLCO metadata, were removed from the analysis. HPV-human integration or HPV-HPV rearrangement events were detected by breakpoints in chimeric split reads, as described previously.^23^

Of 279 participants undergoing HPV-DeepSeek testing, four were excluded: one case and one control because of sequencing failure due to poor specimen quality, and two controls matched to the excluded case. One serial sample was excluded because SNP fingerprinting and reported sex were discordant with the participant’s other specimens.

### Statistical analyses

Statistical analyses were performed using R version 4.4 and SAS version 9.4. Conditional logistic regression, or exact conditional logistic regression when appropriate, was conducted using PROC LOGISTIC in SAS to evaluate associations between ctHPVDNA and oropharyngeal or anal cancer. Biomarker sensitivity and specificity were calculated with 95% confidence intervals using the Wilson score method implemented in the R package “epiR”. Differences in sensitivity and specificity between two biomarkers were assessed using exact McNemar tests implemented in the R package “exact2×2”. Associations between lead time and biomarker positivity were evaluated among cases using logistic regression with a linear term for lead time, implemented in the R package “stats”; Firth’s penalized logistic regression, implemented in the R package “logistf,” was used for anal cancer because of the small sample size. ctHPVDNA sensitivity was also evaluated among HPV16 E6 seropositive cases, who were considered likely to have HPV-associated cancers. Primary analyses used ctHPVDNA and HPV16 E6 measurements at or closest to the case’s diagnosis. Because measurements were not always obtained from the same sample, HPV16 E6 lead times were longer than ctHPVDNA lead times for approximately 16% of cases (**Supplemental Figure 1**). Serial ctHPVDNA measurements were evaluated descriptively to characterize changes in positivity and read counts over time. All statistical tests were two-sided, and a p-value of less than 0.05 was considered statistically significant.

## ACKNOWLEDGMENTS

We thank the National Cancer Institute (Cancer Data Access System) for providing data and biospecimens from the PLCO trial. The Markey Cancer Center’s Biostatistics and Bioinformatics Shared Resource provided statistical assistance (P30 CA177558). The Markey Cancer Center’s Research Communications Office assisted with manuscript and figure preparation.

## USE OF ARTIFICIAL INTELLIGENCE

ChatGPT (OpenAI, GPT-6; accessed in 2026) and Grammarly were used to assist with editorial revisions to the manuscript, including improving clarity, organization, conciseness, and language. The authors reviewed and approved all revisions and take full responsibility for the accuracy and integrity of the manuscript. Artificial intelligence was not used to generate study data or conduct statistical analyses.

## Data and code availability statement

The clinical and epidemiological data used in this study, together with the HPV-DeepSeek-derived biomarker results, are available through the National Cancer Institute’s Prostate, Lung, Colorectal, and Ovarian (PLCO) Cancer Screening Trial Cancer Data Access System, subject to applicable data access requirements and approvals. The deposited HPV-DeepSeek results include HPV detection status, genotype, and quantitative measurements. HPV-DeepSeek sequencing data were processed using a previously described custom bioinformatics pipeline. Code is available in the Zenodo online repository number 10.5281/zenodo.19951200 under terms that protect pending intellectual property. The statistical analyses were performed using established functions from publicly available R packages and standard procedures in SAS. No novel statistical methods or custom statistical algorithms were developed for this study. The software versions, R packages, and SAS procedures used are described in the Methods section. Access to PLCO participant-level data must be obtained independently through the National Cancer Institute’s Cancer Data Access System.

## Disclaimer

Where authors are identified as personnel of the International Agency for Research on Cancer / World Health Organization, the authors alone are responsible for the views expressed in this article, and they do not necessarily represent the decisions, policy, or views of the International Agency for Research on Cancer / World Health Organization.

## Author contributions

Conception and design: KALK, HAR, DF; Methodology: KALK, HAR, DF; Data curation: XF, LC; Statistical analysis: XF, LC; Laboratory analysis: DF, YAI, DD, SE, TW; Provision of study resources: KALK, HAR, DF; Acquisition of funding: KALK, DF; Supervision: KALK, HAR, DF; Writing – original draft: KALK, HAR, DF, LC, XF; Writing – review and editing: All authors; Final approval of manuscript: All authors.

## Prior presentation

These results were presented at the AACR conference in April 2026.

## SUPPLEMENTARY MATERIAL

**Supplemental Figure 1.**
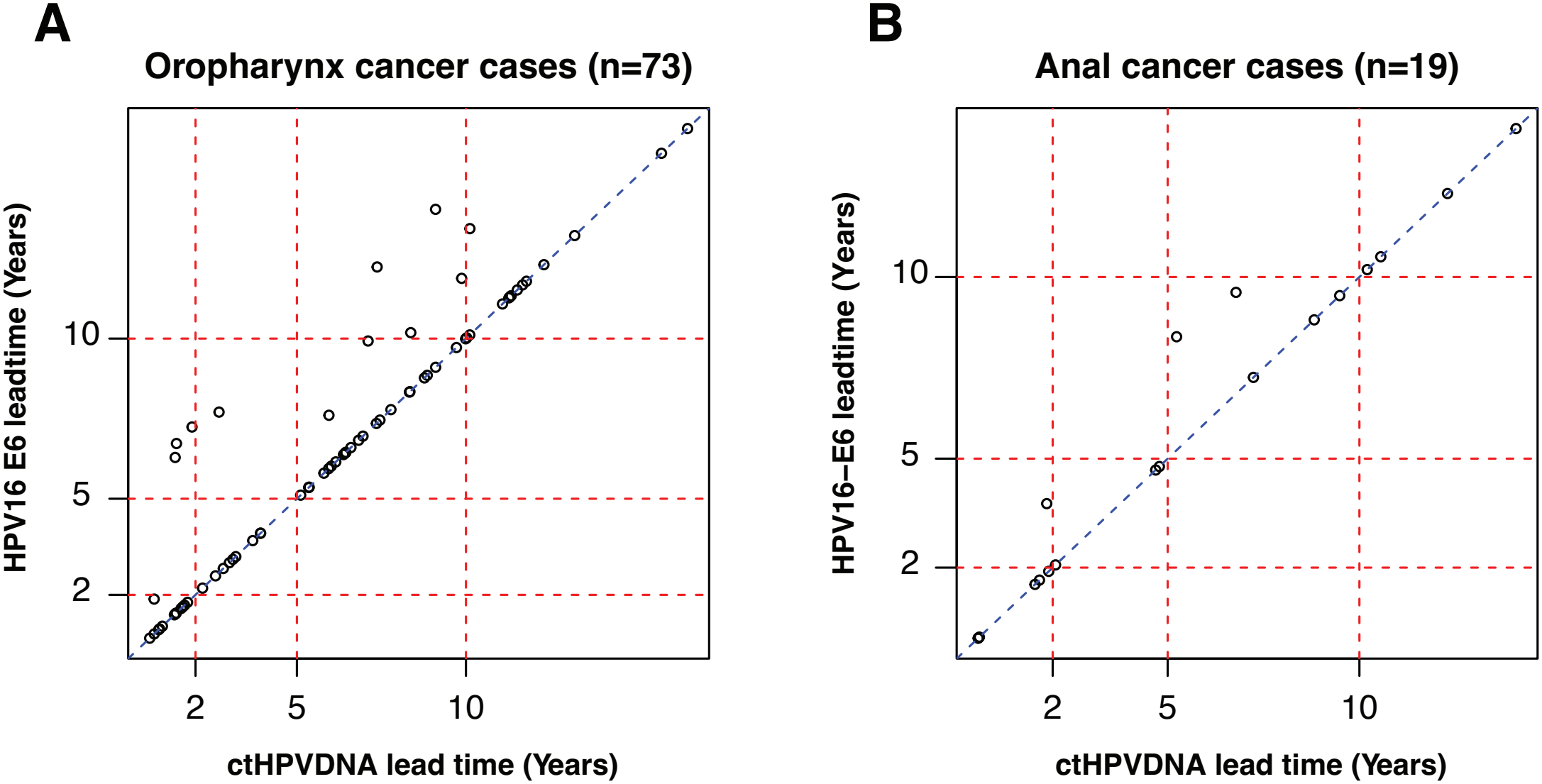
Comparison of Lead Times for HPV16 E6 and ctHPVDNA measurements. Lead times for the HPV16 E6 measurement compared with the ctHPVDNA are shown for (A) oropharyngeal and (B) anal cancer cases. Partial mismatching resulted in longer lead times for the HPV16 E6 measurement than for the ctHPVDNA measurement in approximately 16% of cases of each cancer type.

**Supplemental Figure 2.**
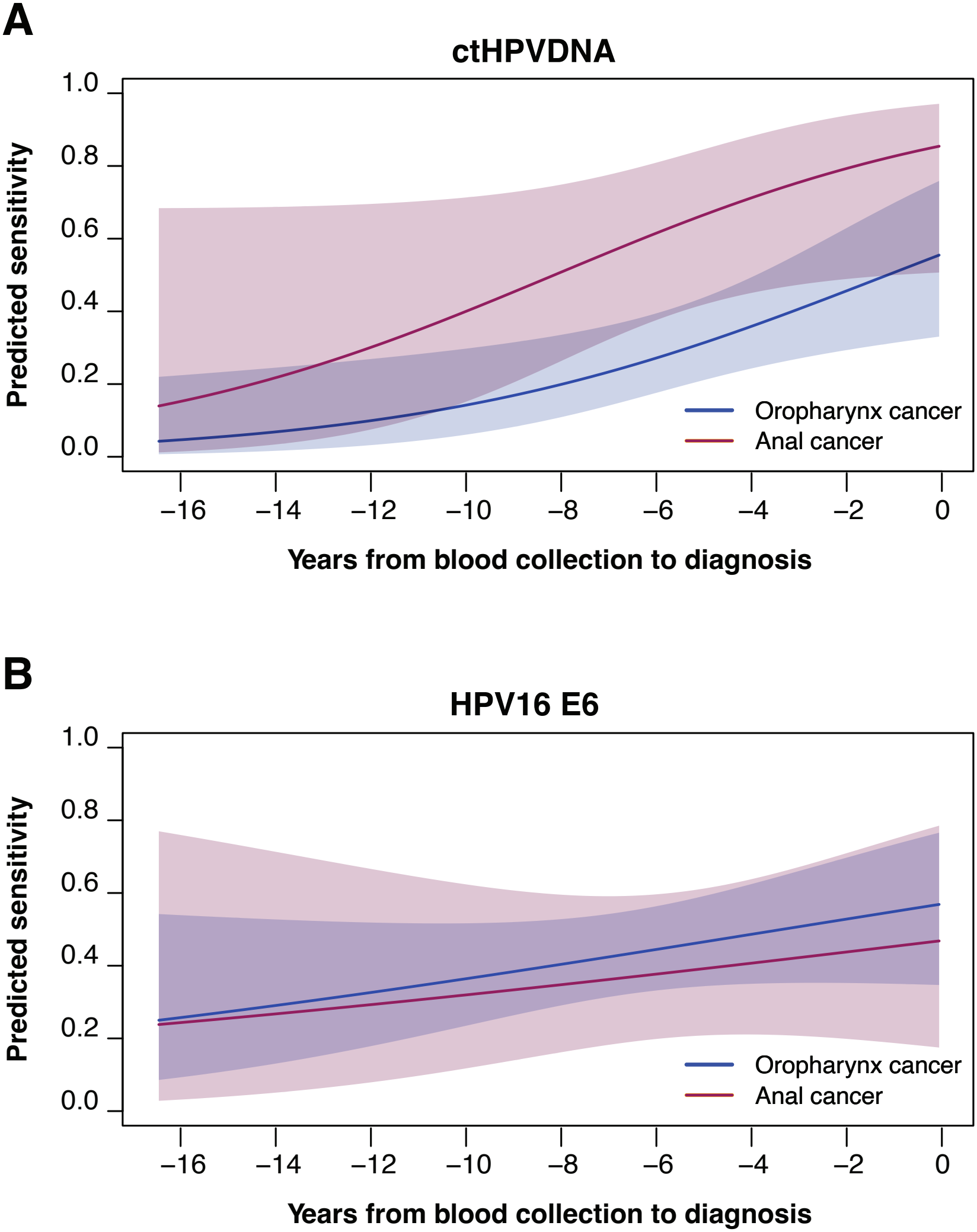
Modeled sensitivity of ctHPVDNA (A) and HPV16 E6 (B) over time in oropharynx and anal cancer cases (n=73 and n=19, respectively). Predicted sensitivity from logistic or penalized logistic regression models is shown on the y-axis, with years from blood collection to diagnosis on the x-axis. Oropharyngeal cancer is presented in blue and anal cancer in red. Shaded bands indicate pointwise 95% confidence intervals.

**Supplemental Figure 3.**
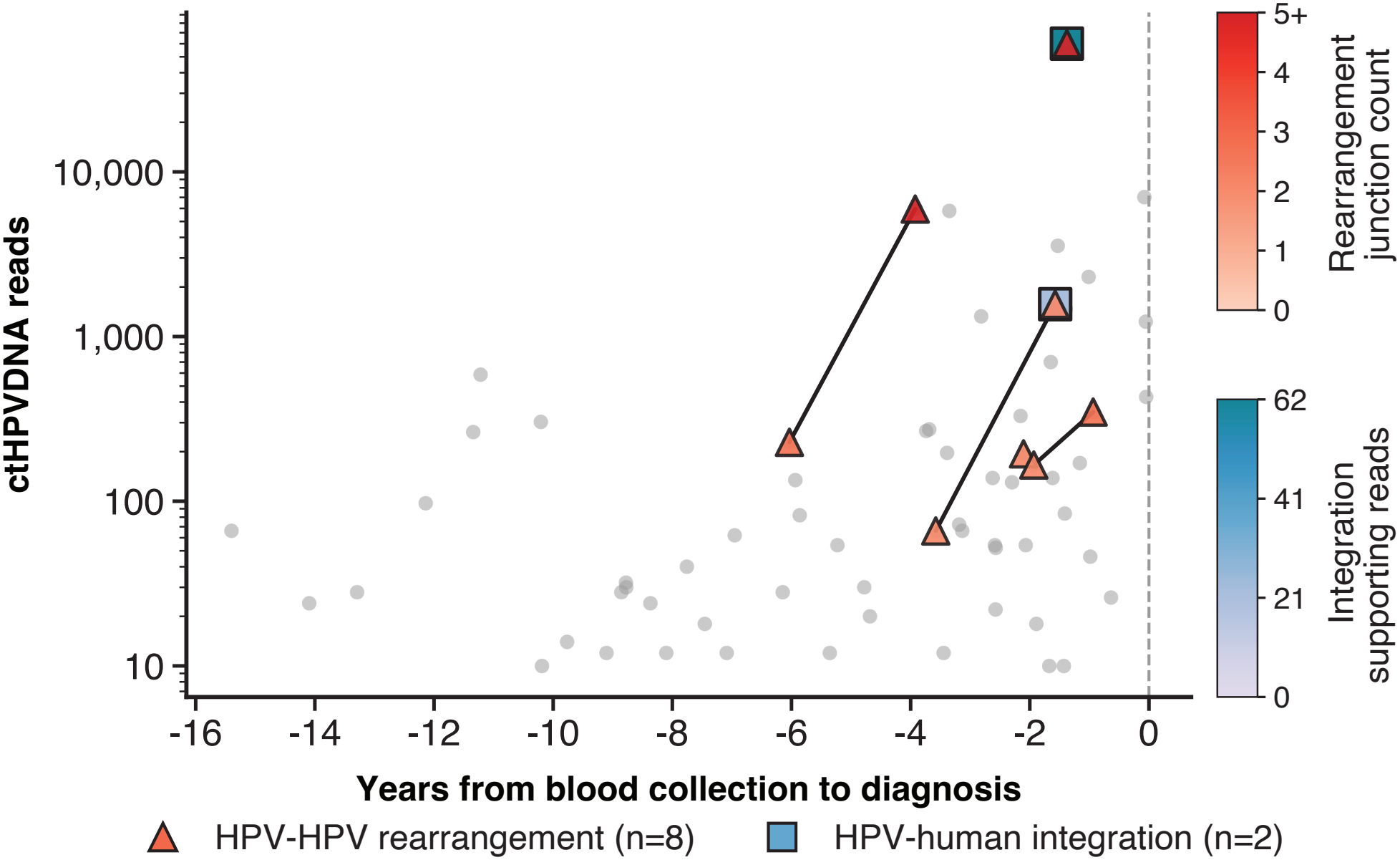
HPV structural genomic alterations detected among oropharyngeal and anal cancer cases. HPV structural genomic alterations detected in prediagnostic plasma from oropharyngeal and anal cancer cases. The y-axis shows ctHPVDNA read counts (log10), and the x-axis shows years from blood collection to diagnosis. Each grey circle represents a ctHPVDNA-positive plasma sample. Red triangles are superimposed on specimens with HPV-HPV genomic rearrangements, with color intensity reflecting the number of distinct rearrangements detected. Blue squares are superimposed on specimens with evidence of HPV integration into the host genome, with color intensity proportional to the total number of chimeric sequencing reads supporting integration breakpoints. Lines connect serial specimens from the same patient in which the identical structural alterations were detected. The vertical dashed line indicates the time of diagnosis.

**Supplemental Table 1.**
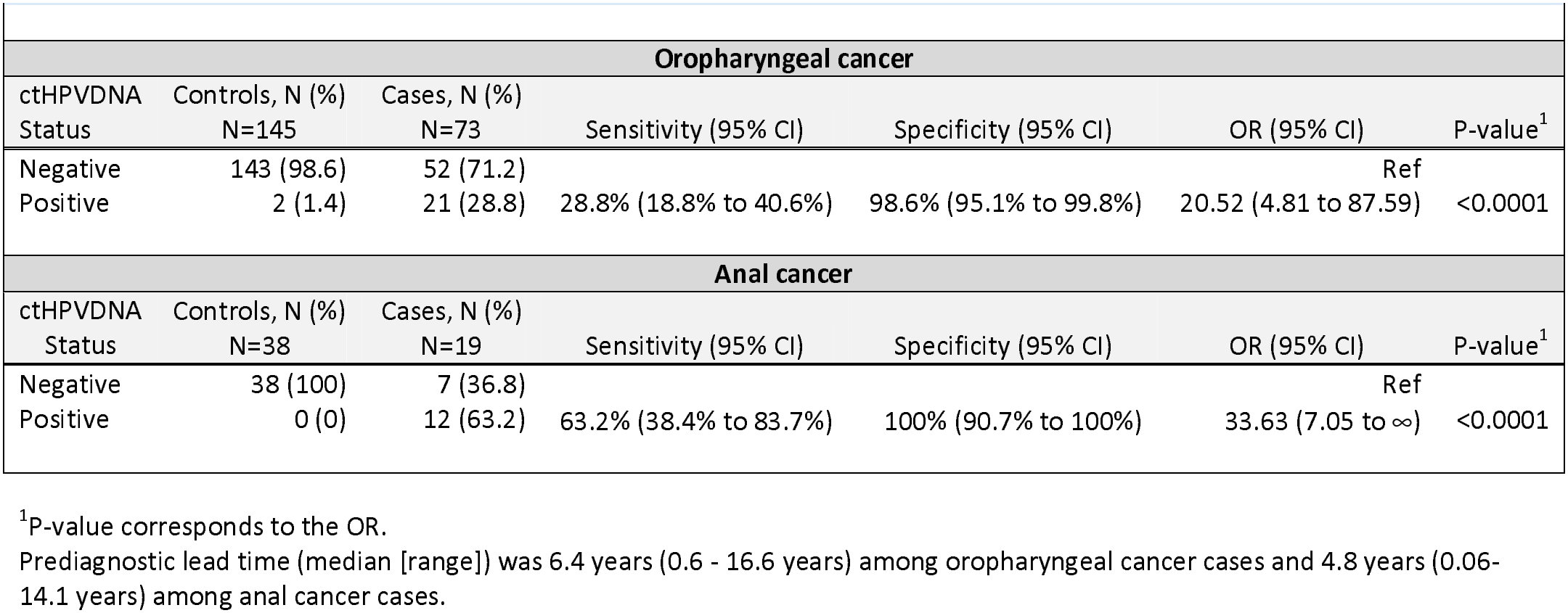
Association between prediagnostic ctHPVDNA and oropharyngeal and anal cancer development among participants selected from the Prostate, Lung, Colorectal, and Ovarian Cancer Screening Trial.

**Supplemental Table 2:** Sensitivity and specificity of ctHPVDNA and HPV16 E6 antibodies for oropharyngeal and anal cancers selected from the Prostate, Lung, Colorectal, and Ovarian Cancer Screening Trial, overall and by lead time prior to diagnosis, excluding subjects with mismatched ctHPVDNA and HPV16 E6 lead times^1^.

|  | **Oropharyngeal Cancer** |  |  |  | **Anal Cancer** |  |  |  |
| **Sensitivity** |  | ctHPVDNA | HPV16 E6 Antibodies |  |  | ctHPVDNA | HPV16 E6 Antibodies |  |
|  | **Case (N)** | **Point Estimate (95% CI)** | **Point Estimate (95% CI)** | ***P*-value** | **Case (N)** | **Point Estimate (95% CI)** | **Point Estimate (95% CI)** | ***P*-value** |
|---|---|---|---|---|---|---|---|---|
| **All Cases** | 60 | 33.3% (21.7% to 46.7%) | 48.3% (35.2% to 61.6%) | 0.022 | 16 | 68.8% (41.3% to 89.0%) | 43.8% (19.8% to 70.1%) | 0.289 |
| Lead time to diagnosis |  |  |  |  |  |  |  |  |
| ≤2 years | 13 | 61.5% (31.6% to 86.1%) | 53.8% (25.1% to 80.8%) | 1 | 6 | 100% (54.1% to 100%) | 33.3% (4.3% to 77.7%) | 0.125 |
| >2 to ≤5 years | 9 | 55.6% (21.2% to 86.3%) | 66.7% (29.9% to 92.5%) | 1 | 3 | 100% (29.2% to 100%) | 100% (29.2% to 100%) | 1 |
| >5 to ≤10 years | 25 | 24.0% (9.4% to 45.1%) | 40.0% (21.1% to 61.3%) | 0.219 | 3 | 0% (0% to 70.8%) | 33.3% (0.8% to 90.6%) | 1 |
| >10 years | 13 | 7.7% (0.2% to 36.0%) | 46.2% (19.2% to 74.9%) | 0.062 | 4 | 50% (6.8% to 93.2%) | 25% (0.6% to 80.6%) | 1 |
| **Specificity** |  | ctHPVDNA | HPV16 E6 Antibodies |  |  | ctHPVDNA | HPV16 E6 Antibodies |  |
|  | **Control (N)** | **Point Estimate (95% CI)** | **Point Estimate (95% CI)** | ***P*-value** | **Control (N)** | **Point Estimate (95% CI)** | **Point Estimate (95% CI)** | ***P*-value** |
| **All Controls** | 119 | 98.3% (94.1% to 99.8%) | 100% (96.9% to 100%) | 0.500 | 32 | 100% (90.3% to 100%) | 100% (90.3% to 100%) | 1 |

<sup>1</sup>Twelve oropharyngeal cancer cases and three anal cases with mismatched ctHPVDNA and HPV16 E6 lead times were excluded. One oropharyngeal cancer case with a missing HPV16 E6 value was also excluded. The corresponding twenty-six oropharyngeal cancer control and six anal cancer controls were also excluded.

**Supplemental Table 3:** Sensitivity of ctHPVDNA among HPV16 E6 seropositive oropharyngeal and anal cancer cases selected from the Prostate, Lung, Colorectal, and Ovarian Cancer Screening Trial, overall and by lead time prior to diagnosis.

|  | **HPV16 E6 Seropositive Oropharyngeal Cancer Cases** |  | **HPV16 E6 Seropositive Anal Cancer Cases** |  |
| **Sensitivity** |  | ctHPVDNA |  | ctHPVDNA |
|  | **Case (N)** | **Point Estimate (95% CI)** | **Case (N)** | **Point Estimate (95% CI)** |
|---|---|---|---|---|
| All Cases | 31 | 61.3% (42.2% to 78.2%) | 7 | 71.4% (29.0% to 96.3%) |
| Lead time to diagnosis<sup>1</sup> |  |  |  |  |
| ≤2 years | 7 | 100% (59.0% to 100%) | 2 | 100% (15.8% to 100%) |
| >2 to ≤5 years | 6 | 83.3% (35.9% to 99.6%) | 3 | 100% (29.2% to 100%) |
| >5 to ≤10 years | 12 | 50.0% (21.1% to 78.9%) | 1 | 0.0% (0.0% to 97.5%) |
| >10 years | 6 | 16.7% (0.4% to 64.1%) | 1 | 0.0% (0.0% to 97.5%) |

<sup>1</sup>Subgroups were determined by the lead time of ctHPVDNA.

